# Artefacts Classification for Orthopantomogram (OPG) Quality Monitoring

**DOI:** 10.64898/2026.12.21.26371189

**Authors:** Dalya Sharaf, Kashif Rajpoot, Fatima Boud, Alexander Maniangat Luke

## Abstract

**Objective:** This study proposes an automatic artefacts classification in orthopantomograms (OPGs) caused by positioning errors, providing AI-assisted quality-control reports that support dental radiographic technicians and streamline annual performance evaluations.

**Methods:** A dataset of 700 panoramic dental radiographs was collected from Ajman University clinical practice and categorized into seven common artefact classes. Five pre-trained CNN model architectures were trained under three augmentation regimes (0x, 1x, 15x) using random 80:20 splitting and stratified 5-fold cross-validation.

**Results:** With 15x augmentation, all pre-trained models exceeded 90% test accuracy; ResNet-50 reached 92.90% (random split) and EfficientNet-B0 reached 95.89% ± 0.36% under stratified 5-fold cross-validation. ANOVA confirmed statistically significant accuracy gains from augmentation (p < 0.001).

**Conclusion:** A transfer-learning-based CNN pipeline combined with extensive data augmentation reliably classifies OPG positioning artefacts.

**Significance:** The proposed pipeline can automate objective quality assessment in dental radiography, reduce observer variability, support technician training, and improve the reliability of routine performance reviews.

**Clinical Significance:** The proposed deep learning model provides an objective and efficient approach for identifying common OPG positioning artefacts, supporting quality assurance in dental imaging and facilitating timely corrective actions to improve diagnostic image quality and patient safety.

## I. Introduction

**O**rthopantomography (OPG), commonly known as panoramic radiography, is a cornerstone of modern dental imaging. This technique captures a comprehensive two-dimensional image of the entire maxillofacial complex — the upper and lower jaws, all teeth, the temporomandibular joints (TMJ) (Fig. 1), and adjacent anatomical structures — in a single, non-invasive scan. Its speed, comfort, and wide diagnostic scope make it a first-line tool in general dentistry, orthodontics, oral surgery, prosthodontics, and forensic applications [25,26].

**Fig 1.**
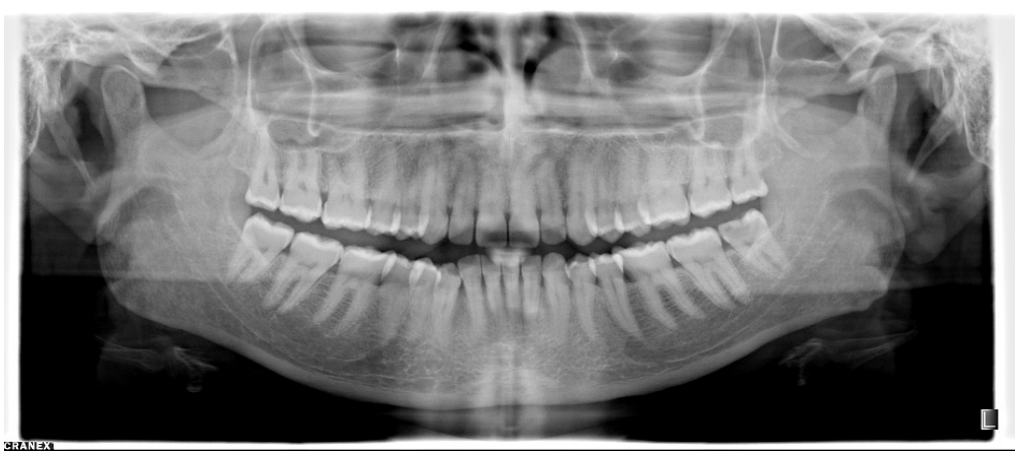
Orthopantomogram (OPG) of normal anatomy with correct patient positioning.

Clinically, OPG is invaluable for detecting pathologies that may not otherwise be evident during routine examinations. It facilitates the diagnosis of impacted teeth, cysts, tumors, bone lesions, and trauma-related injuries [25,27]. Its role in orthodontic planning is critical, enabling assessment of jaw development and tooth eruption [25,26]. In addition, panoramic radiographs are integral in evaluating periodontal bone loss, planning dental implants, and managing temporomandibular disorders [26,27]. Importantly, they also serve as permanent medicolegal documentation, providing an objective record of a patient’s oral health status at a specific time point.

OPG is notable for uncovering incidental findings that may significantly influence treatment decisions. One large-scale study [28] analyzing over 2,700 OPGs reported that 20.3% revealed findings that altered clinical judgment or care plans, reinforcing the modality’s value in early pathology detection and risk mitigation.

Recent advances, particularly the utilization of artificial intelligence (AI), have expanded the scope and accuracy of OPG interpretation. Deep learning models can now differentiate dental structures such as enamel and dentin, enabling automated assessments of tooth wear and structural loss [29,30]. Recent studies [1] have shown that AI can classify oral pathologies from OPGs with high accuracy, supporting clinical decision-making and reducing observer variability. Other work found AI tools to be highly sensitive and specific in identifying osteoporosis via panoramic radiographs [2], and convolutional neural networks (CNNs) have proven efficient enough for real-time clinical deployment in caries and anomaly detection [3].

Despite these advances, the diagnostic quality of OPGs remains heavily dependent on correct patient positioning, a well-documented source of imaging errors. Studies by Dhillon et al. [4] and Akarslan et al. [5] identified positioning errors in 89% and 62.4% of cases respectively, with only 11% and 37.6% of radiographs being error-free. The most prevalent issue across both studies was failure to position the tongue against the palate, which introduces a radiolucent band over the maxillary teeth and can obscure key anatomical landmarks.

### A. Common Positioning Errors

The positioning faults below are grouped into five physical error categories. These map onto the seven image classes used for classification in this study: the five positioning faults give rise to the chin-position, head-position, anterior–posterior/biting, tongue-shadow, and cervical-spine artefact classes, to which a control class (correctly positioned images) and a ghost-image class (caused by metallic objects rather than positioning) are added, giving seven classes in total. Detailed descriptions of each error category and their visual manifestations are provided in Appendix A.

*Chin misalignment* is one of the most frequent error categories. When the chin is held too high, the occlusal plane appears flattened, the hard palate is superimposed on the roots, and the maxillary incisors become blurred. Conversely, when the chin is too low, a V-shaped mandible and an exaggerated “smile line” appear because of downward curvature of the occlusal plane.

*Head rotation or tilt* causes asymmetry in which one side of the image appears enlarged while the other is compressed, with one condyle visibly higher than the other and distorted jaw alignment.

*Anterior–posterior placement errors* produce characteristic distortions. When the patient is positioned too far forward, the anterior teeth appear narrow and blurred and the cervical spine may be superimposed on the mandible. When positioned too far back, the anterior teeth appear wide and hazy, and ghost images of the spine and mandible become common.

*Failure to place the tongue against the palate* leaves radiolucent air spaces across the maxilla, obscuring apical regions. *Slumped posture* superimposes the cervical spine over the anterior mandible, creating pyramid-shaped opaque artefacts.

These positioning mistakes give rise to multiple diagnostic artefacts: magnification and distortion that cause teeth to appear overlapped or blurred, ghost images (especially from posterior structures), and superimpositions in which the cervical vertebrae or hyoid bone overlap the mandible or incisors. The presence of such artefacts compromises diagnostic reliability and may necessitate repeat imaging, thereby increasing radiation exposure and patient risk. As noted by Dhillon et al. [4] and Akarslan et al. [5], these errors are largely preventable through improved operator training, strict adherence to imaging protocols, and clear patient instructions.

Complementing these findings, Salami et al. [6] conducted an audit in a paediatric dental setting and reported notable deviations from radiographic quality benchmarks, including improper collimation and suboptimal image centering, underscoring the need for continuous professional development in digital radiography to uphold diagnostic standards and minimize unnecessary retakes. Beyond per-image quality control, there is a recognized need for periodic (for example, annual) auditing and reporting of radiographic quality at the operator and clinic level. Such routine quality reporting underpins continuing professional development, supports regulatory compliance, and helps sustain diagnostic standards over time, yet it remains labor-intensive and is rarely automated [31,32].

Among the deep learning methods used in dental radiography, CNNs are the most prominent because they are designed to process image data and to automatically learn discriminative features such as caries, restorations, periodontal bone loss, and anatomical landmarks, thus significantly reducing the dependence on manual interpretation. Recent work [33,34] has demonstrated the effectiveness of CNNs in classifying various types of dental radiographs with accuracy above 98% using models such as ResNet-34 and Capsule Networks; explainable AI methods have been used to highlight the most relevant regions for classification [7]. A 2024 study [8] used a VGG-16 transfer-learning model to discriminate real intraoral radiographs from artificial training images on acrylic blocks, achieving 98.8% accuracy and significantly outperforming traditional classifiers. Deep learning has also shown promise in caries detection, tooth segmentation, and age estimation [9].

In summary, OPG imaging remains a cornerstone of dental diagnostics, yet its diagnostic value is frequently undermined by positioning errors. The present work targets this gap by proposing an AI-driven artefact-classification pipeline that supports objective image quality control and structured technician feedback.

## II. Literature Review

Panoramic radiography (OPG) is a foundational imaging modality in dental diagnostics, offering a comprehensive two-dimensional visualization of the maxillofacial complex including the jaws, temporomandibular joints, teeth, and surrounding structures. Its broad anatomical coverage, non-invasive nature, and utility in routine examinations and complex treatment planning make it indispensable in modern dentistry. However, the diagnostic accuracy of panoramic radiographs is highly contingent upon image quality, which can be compromised by technical artefacts, patient positioning errors, and operator inconsistencies.

Quality assurance (QA) in dental radiography ensures that imaging procedures deliver diagnostically acceptable results while minimizing patient exposure, in line with the ALARA principle (“As Low as Reasonably Achievable”) [35]. According to the National Radiological Protection Board (NRPB) [24], radiographic images are classified into three grades: Grade 1 (excellent, no errors, optimal for diagnosis), Grade 2 (acceptable, minor errors but still diagnostically useful), and Grade 3 (unacceptable, major errors requiring retakes).

A pivotal study by Dhillon et al. [4] found that only 11% of OPGs were error-free; failure to position the tongue against the palate was the most common issue (55.7%). Other frequent positioning mistakes included slumped posture (35%), anterior–posterior misalignment (18–30%), and head tilt (12.7%). These errors produced image artefacts such as anatomical distortion, ghost images, and obscured regions, directly impairing diagnostic reliability.

Salami et al. [6] extended these findings through an audit of intraoral digital radiographs in a postgraduate paediatric clinic and reported significant deviations from national QA standards, particularly in collimation and image centring, underscoring the need for ongoing operator training and adherence to standardized protocols. Choi et al. [18] reported that, even in clinics equipped with digital systems, positioning errors and mismanaged exposure remained widespread, pointing to procedural shortcomings rather than technological deficits. Studies by Akarslan et al. [5] and Rondon et al. [19] further emphasize that consistent alignment of anatomical reference planes, stabilized patient posture, and rigorous technician training are essential to minimize diagnostic errors.

Artefacts introduced by improper patient positioning are not merely technical nuisances — they can lead to false diagnoses or require repeat exposures, thereby increasing radiation risk. Common examples include excessive chin elevation (blurred maxillary incisors, flattened occlusal plane), chin positioned too low (exaggerated “smile line,” distorted mandibular apices), slouched posture (superimposition of the cervical spine over diagnostic regions), and failure to press the tongue against the palate (a radiolucent band obscuring maxillary roots).

Akarslan et al. [19] observed that almost 46.3% of radiographs had palatoglossal airspace artefacts due to poor tongue placement, while Salami et al. [6] reported that approximately 25% of images were diagnostically unacceptable and required re-exposure. These findings confirm that most OPG artefacts are operator-dependent and therefore preventable through structured training and standardization.

To address persistent radiographic errors, recent research has turned to artificial intelligence, particularly deep learning and CNNs, for automated image assessment and error detection. CNNs excel at visual pattern recognition and have proven adept in dental tasks such as caries detection, anomaly classification, tooth segmentation, and even systemic disease screening through OPG analysis. Laishram and Thongam [1] applied lightweight CNN models and transfer learning to detect caries and anomalies in panoramic X-rays, demonstrating high diagnostic precision suitable for real-time clinical use. Ghasemi et al. [2] performed a meta-analysis of AI systems for osteoporosis detection from dental images, reporting pooled sensitivity and specificity values exceeding 80% and indicating broader systemic-diagnostic potential. Self-supervised learning approaches have also shown promise in reducing the need for labelled data: a recent study developed a CNN-based system that identified caries with high accuracy even in images compromised by noise or positioning artefacts. A meta-analysis by Qayyum et al. [20] reported an average CNN diagnostic accuracy of 87.9%, confirming the robustness of CNNs under varied imaging conditions.

In a systematic review of 41 AI studies applied to OPGs, [20] noted that 85% of models used CNNs for detection, classification, or segmentation. Although some studies attempted to enhance input image quality or filter out poor-quality images, inconsistent QA standards across datasets highlighted the urgent need for standardized quality benchmarks.

The breakthrough in deep learning for image classification began with AlexNet [9]. This model, which won the ImageNet Large Scale Visual Recognition Challenge (ILSVRC), introduced innovations like ReLU activation, dropout, and overlapping pooling. AlexNet’s architecture of five convolutional layers and three fully connected layers laid the foundation for modern CNN applications in medical imaging, proving that deep architectures could vastly outperform traditional machine-learning approaches.

Building on AlexNet, VGG-16 [21] emphasized architectural simplicity through the use of uniform 3×3 convolutional filters, stacked deeper to achieve 16 layers. Its strength lies in transfer learning: pretrained on large-scale datasets like ImageNet, VGG-16 has been successfully adapted for medical imaging tasks, including dental radiograph classification, where annotated datasets are limited.

As networks grew deeper, performance often plateaued due to vanishing gradients. ResNet [14] solved this with residual connections, allowing gradients to flow across layers without degradation. With architectures like ResNet-50 and ResNet-101, this model has become a cornerstone in medical imaging for detecting subtle pathologies, including anomalies in panoramic dental radiographs, by effectively combining low- and high-level features.

While AlexNet, VGG, and ResNet are powerful, their computational demands can limit clinical deployment. MobileNet and MobileNetV2 address this by introducing depthwise separable convolutions, dramatically reducing model size and inference time without substantial accuracy loss [14]. These lightweight models are especially suitable for real-time dental X-ray analysis at the chairside, making them practical tools for adoption in clinics with limited computational resources.

The most recent advance is EfficientNet (Tan & Le, 2019), which scales CNNs systematically in depth, width, and resolution for optimal performance. The EfficientNet-B0 to B7 series achieves state-of-the-art accuracy with far fewer parameters compared to earlier CNNs. In a recent study, EfficientNet-B7 achieved 84.4% top-1 accuracy and 97.1% top-5 accuracy in skin cancer classification while being 8.4 times smaller than competing CNNs [15]. Its scalability and efficiency make EfficientNet a promising candidate for future dental-radiography applications where both precision and speed are paramount.

## III. Methodology

### A. Data Collection

Between 2022 and 2024, 700 orthopantomogram (OPG) images were collected from dental clinics at Ajman University. These images represent a diverse dataset, capturing a range of patient demographics, anatomical variations, and image quality. Both common and uncommon error types seen in clinical practice were included.

All radiography scans were acquired with the CRANEX D OPG imaging system, a popular digital panoramic device known for its reliable image quality. SOREDEX SCANORA diagnostic software (build 5.2.6.5) was used to export the images in their original resolution and format, preserving metadata such as exposure parameters, acquisition dates, and diagnostic notes. Ethical approval was obtained from the appropriate Institutional Review Board on 24 April 2025 (Project No.: D-F-H-17-Mar). All images were anonymized prior to analysis to protect patient privacy.

### B. Data Preparation and Labelling

The dataset was methodically separated into seven distinct groups (Fig. 2), each containing 100 images. Group 1 (control images) comprises OPGs with the patient positioned correctly and no obvious technical flaws. Group 2 (ghost images) contains pictures with ghost-like effects, usually due to metallic objects or ill-prepared patients. Group 3 (biting errors) holds images with diagnostic limitations caused by improper biting or occlusal positioning. Group 4 (tongue-shadow errors) consists of OPGs in which incorrect tongue placement obscures anatomical features with dark shadows. Group 5 (cervical-spine errors) contains images contaminated by cervical vertebrae superimposed on the diagnostic area. Group 6 (chin-position errors) is composed of OPGs that exhibit obvious distortions or artefacts due to incorrect vertical chin positioning. Group 7 (head-position errors) collects images that show asymmetry or blurring due to incorrect head alignment (tilt or rotation).

**Fig 2.**
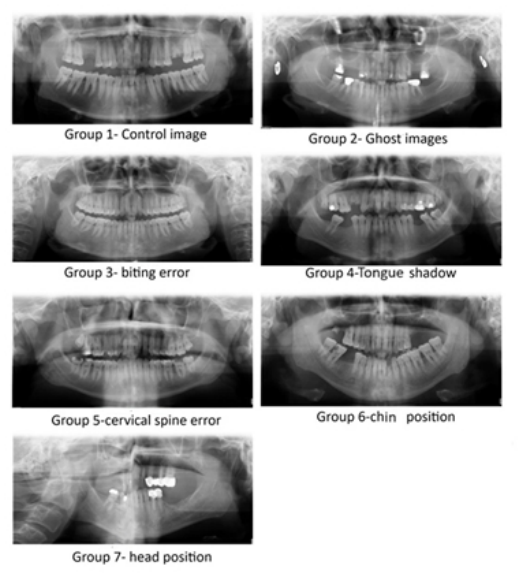
The seven predefined classes used for artefact classification: Group 1 — Control image; Group 2 — Ghost images; Group 3 — Biting error; Group 4 — Tongue shadow; Group 5 — Cervical-spine error; Group 6 — Chin position; Group 7 — Head position.

Every image was rigorously labelled. Images were first categorized using acquisition notes and a preliminary review. A group of three dental radiologists and two X-ray technicians, each with a minimum of five years of clinical experience, then carefully examined each picture to confirm its class label. To ensure high inter-rater reliability and consistency, disagreements or unclear cases were discussed collectively until a consensus was reached (47 cases required consensus discussion).

### C. Project Environment and Resources

The experiments were conducted on an HP/Dell i5 workstation with 16 GB DDR4 RAM, a 512 GB NVMe SSD, and Windows 10. GPU resources were accessed through a virtual lab environment (provided by the University of Birmingham; GPU: NVIDIA Tesla T4 (16 GB VRAM)) to enable accelerated training. The dataset consisted of OPG panoramic dental radiographs in JPEG and PNG format. For data augmentation, the pipeline leveraged core image transformations (brightness, contrast, saturation, cropping, resizing, blur, sharpen, emboss, edge enhancement).

Training employed PyTorch and used standard image pre-processing (resizing, normalization, augmentation). A combination of pre-trained models (ResNet-50, ResNet-101, MobileNetV2, EfficientNet-B0, VGG-16) were implemented for comparative analysis. The programming environment was a Conda environment using Python 3.11.5+, with PyTorch, Pandas, NumPy, OpenCV, tqdm, Matplotlib, and Seaborn.

These architectures were selected to span the main design philosophies of modern CNNs while remaining feasible to fine-tune on a small medical-imaging dataset. ResNet-50 and ResNet-101 use residual connections that stabilise the optimisation of deep networks; EfficientNet-B0 applies compound scaling to reach competitive accuracy with far fewer parameters, reducing the risk of overfitting on limited data; MobileNetV2 uses depthwise-separable convolutions to give a lightweight model suited to chairside, real-time deployment; and VGG-16 provides a widely used, architecturally simple transfer-learning baseline. All five are well established for medical-image transfer learning, which makes them appropriate and comparable backbones for the artefact-classification task.

### D. Data Pre-processing

For quality control and privacy, every image underwent a cropping procedure to remove patient identifiers and extraneous borders, yielding pre-processed images with identical dimensions (Fig. 3). Through normalization and cropping, all training-phase images are of consistent size and free of privacy-sensitive features.

**Fig 3.**
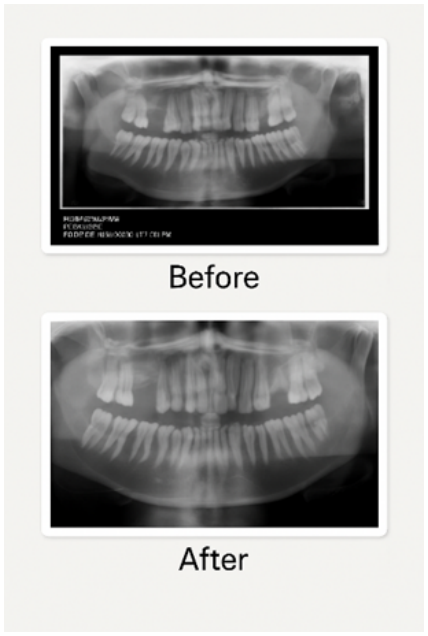
OPG image before (top) and after (bottom) cropping to remove patient identifiers and extraneous borders.

Three separate versions of the dataset were created to study the effect of data availability and augmentation (Fig. 4). Approach 1 used the small dataset of 700 unmodified images, split 560/140 train/test. Approach 2 applied 1x data augmentation, doubling the dataset to 1,400 images (1,120 train, 280 test). Approach 3 used a 15x augmentation plan that produced 11,200 images (8,960 train, 2,240 test). Augmentation methods included Gaussian blur, motion blur, edge enhancement, contrast and brightness adjustment, noise injection, and smoothing. Crucially, the train/test partition was performed before augmentation, and augmentation was applied independently within each subset. As a result, the augmented variants of any given image were confined to a single subset, so no augmented copy of a training image appeared in the test set. This prevents data leakage and ensures that the reported accuracies are not inflated by bias from the augmentation process.

**Fig 4.**
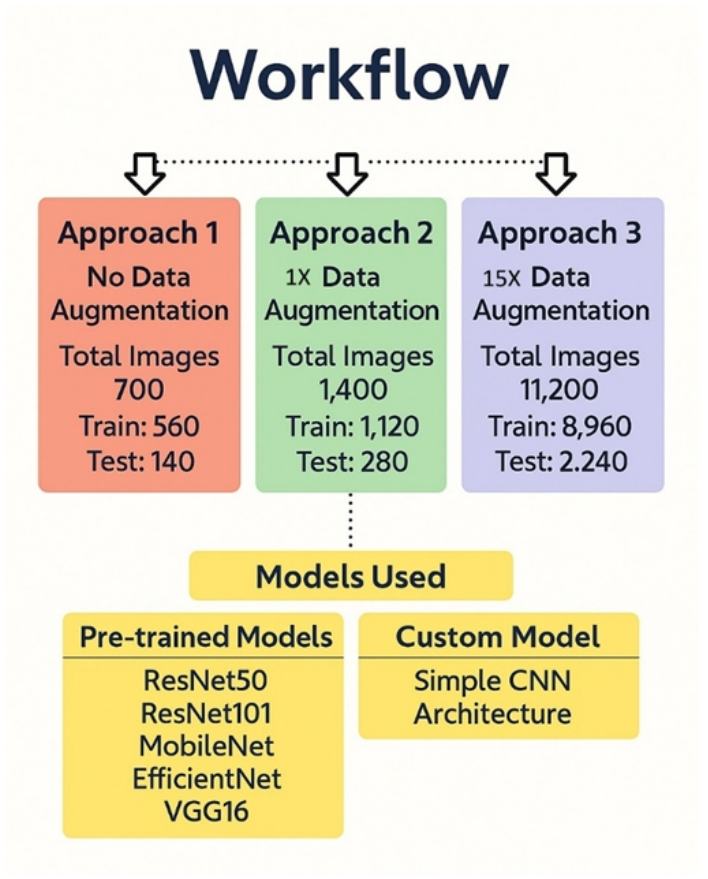
Workflow showing the three data approaches (no augmentation, 1x augmentation, 15x augmentation) and the model families evaluated.

### E. Data Splitting

#### 1) Random splitting

Dividing the dataset into training and testing subsets is essential because it ensures that the model is evaluated on unseen data. The training set teaches the model patterns, correlations, and characteristics within the data, while the testing set remains separate and supports an impartial estimate of model performance. Without this separation, the model may simply memorize the training data and overfit. A balanced 80/20 split allows researchers to assess performance across all classes and ensures no class is underrepresented, which is particularly important in image-classification tasks.

#### 2) Stratified K-fold cross-validation

K-fold cross-validation is a robust strategy for evaluating a model on unseen data. Rather than using a single training/test split, the dataset is partitioned into K equal-sized folds; the model is trained K times, each time using K−1 folds for training and the remaining fold for testing. The procedure rotates so that each fold serves as the test set exactly once. The performance metrics (accuracy, loss, precision, recall) are then averaged over all folds. This is particularly valuable for small or imbalanced datasets because all samples are eventually used for both training and evaluation.

In this study, stratified 5-fold cross-validation was implemented on the OPG dataset using EfficientNet-B0 and ResNet-50, the two architectures that achieved the highest test accuracy in the random-split stage. Because stratified 5-fold cross-validation trains every model five times across all three dataset sizes, it is computationally expensive; the evaluation was therefore focused on these two leading models to confirm, under a more rigorous protocol, the trends already observed for the full set of architectures. Each fold was trained with Cross-Entropy loss and the Adam optimizer; training and validation accuracy and loss were tracked across epochs, and a confusion matrix and classification report were generated. The overall performance was summarized by computing the mean accuracy and loss with the standard deviation across all folds. This procedure provides a comprehensive view of the model’s stability and reliability and ensures that the reported results are not dependent on a single data split.

### F. Pre-trained Models

Training began with ResNet-50 for 20 epochs, recording train/validation accuracy, classification report (precision, recall, F1-score), confusion matrix, and a summary of test accuracy at each epoch, with the highest value retained. The same protocol was then applied to ResNet-101, EfficientNet-B0, MobileNetV2, and VGG-16 for each of the three augmentation approaches.

## IV. Results and Discussion

This section evaluates how each model performs by comparing the prediction results across the three dataset variants. Test accuracy is reported for the 700-, 1,400-, and 11,200-image datasets. Table I compares the performance of the five pre-trained architectures (ResNet-50, ResNet-101, MobileNetV2, EfficientNet-B0, VGG-16) under three augmentation conditions: without augmentation (0×), with *1*x augmentation, and with 15x augmentation. The reported metric is test accuracy with the corresponding dataset sizes (Table I).

**TABLE I.**
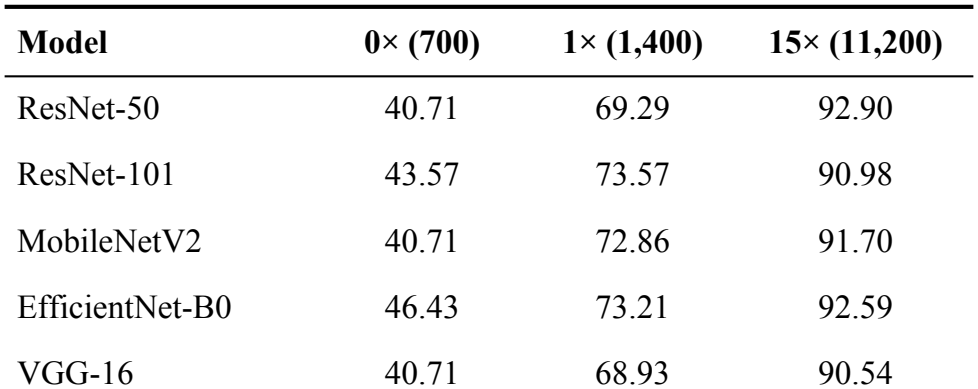
Testing Accuracy (%) Across Augmentation Levels.

| **Model** | **0× (700)** | **1× (1,400)** | **15× (11,200)** |
|---|---|---|---|
| ResNet-50 | 40.71 | 69.29 | 92.90 |
| ResNet-101 | 43.57 | 73.57 | 90.98 |
| MobileNetV2 | 40.71 | 72.86 | 91.70 |
| EfficientNet-B0 | 46.43 | 73.21 | 92.59 |
| VGG-16 | 40.71 | 68.93 | 90.54 |

### A. Without Data Augmentation (0×)

With a dataset of 700 images (560 train / 140 test), all pre-trained models reached very low test accuracy (40–46%) as shown in Table I, despite fitting the training data well. This indicates overfitting: the models memorized the small training set but failed to generalize to unseen test data.

### B. With 1x Data Augmentation

Doubling the dataset to 1,400 images (1,120 train / 280 test), all pre-trained models improved substantially in test accuracy. ResNet-101 (73.57%) and EfficientNet-B0 (73.21%) were the top performers, followed by MobileNetV2 (72.86%); VGG-16 (68.93%) improved markedly from its poor performance without augmentation. This stage shows that data augmentation reduces overfitting and improves generalization, although a residual generalization gap remained.

### C. With 15x Data Augmentation

With the dataset increased to 11,200 images (8,960 train / 2,240 test), all pre-trained models achieved test accuracy above 90% (Table I), with ResNet-50 leading at 92.90%, followed closely by EfficientNet-B0 (92.59%) and MobileNetV2 (91.70%). VGG-16 and ResNet-101 also crossed 90%. This shows that with sufficient augmented data, pre-trained models generalize very well, with minimal overfitting and stable convergence.

Deep learning models such as ResNet, VGG, and EfficientNet have millions of parameters. With such a small dataset, before 15x augmentation, the models quickly memorized the training images but could not generalize to unseen test images. This is the classic overfitting pattern that explains why test accuracy dropped to about 40% even though the models fitted the training data closely. The original dataset also failed to cover the full diversity of variations seen in real OPGs (different contrast, brightness, blurriness, noise, etc.), so the model learned only a limited pattern and failed when test images looked slightly different.

With data augmentation (1× and especially 15x), synthetic variations of each image were generated using transformations such as different contrast, brightness, blurriness, and noise. This increased the data size from 700 to 11,200 images and forced the model to learn general, invariant features (shapes, edges, structures) rather than memorize exact pixel patterns. As a result, the models generalized much better, pushing test accuracy above 90%.

For each dataset and model trained, a confusion matrix, classification report, and summary were generated. Because ResNet-50 with 15x data augmentation achieved the highest random-split accuracy, we discuss how this model performs in each class (Fig. 5). Most predictions are correct, showing excellent classification overall: control images, ghost images, chin-position errors, and head-position errors are recognized with accuracy above 95%. Tongue-shadow and cervical-spine errors are the most challenging groups: they show more misclassifications, particularly with each other and with biting errors, suggesting that these categories share overlapping visual characteristics that are harder to separate.

**Fig 5.**
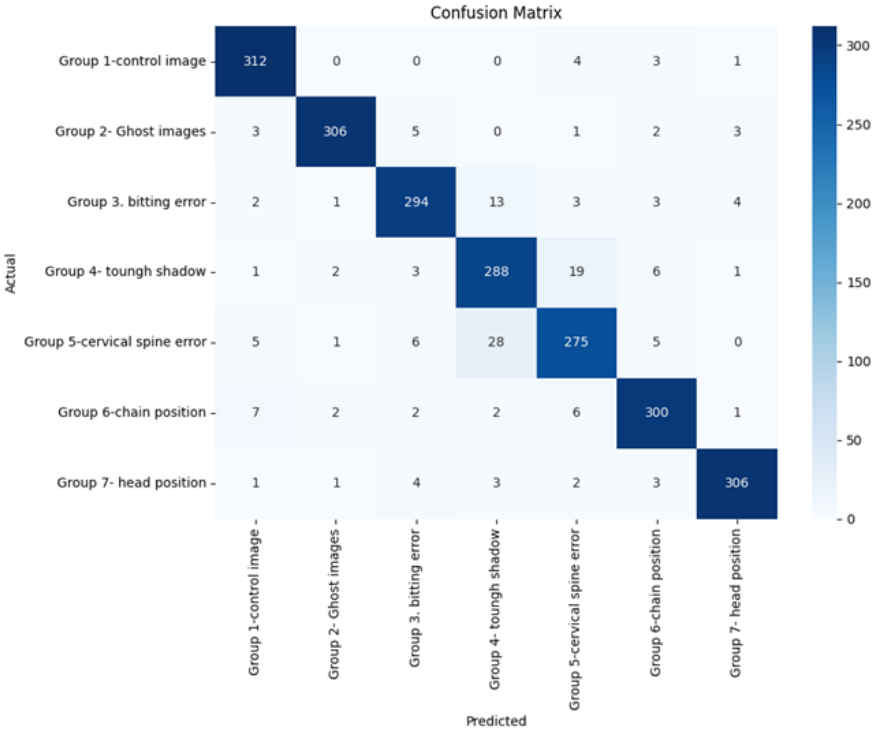
Confusion matrix for ResNet-50 trained on the 15x augmented dataset.

Table II shows the classification performance metrics (precision, recall, F1-score, and support) for seven OPG categories, each with 320 test samples. The model performs best on ghost images (F1: 0.97) and head-position errors (F1: 0.96), showing strong recognition of distinctive artefacts. Control images are also well identified (F1: 0.96), suggesting the model reliably separates clean radiographs from error cases. Tongue shadow (F1: 0.88) and cervical-spine error (F1: 0.87) are the most difficult classes, likely because they share visual cues with other positioning errors. Overall, all F1-scores exceed 0.87, reflecting a high-performing and reliable classification model.

**TABLE II.** Classification Report — ResNet-50, 15x Augmentation (Approach 3)

| **Class** | **Precision** | **Recall** | **F1-Score** | **Support** |
|---|---|---|---|---|
| Control image | 0.94 | 0.97 | 0.96 | 320 |
| Ghost images | 0.98 | 0.96 | 0.97 | 320 |
| Biting error | 0.94 | 0.92 | 0.93 | 320 |
| Tongue shadow | 0.86 | 0.90 | 0.88 | 320 |
| Cervical-spine error | 0.89 | 0.86 | 0.87 | 320 |
| Chin-position error | 0.93 | 0.94 | 0.93 | 320 |
| Head-position error | 0.97 | 0.96 | 0.96 | 320 |

For the second part of this study, stratified 5-fold cross-validation was applied to ensure that data splitting was performed correctly and to minimize bias during model training. This method provides a more robust evaluation by allowing every sample to be used in both training and validation across different folds. Due to time constraints, stratified K-fold cross-validation was applied only to the models that had previously achieved the highest accuracy, namely ResNet-50 and EfficientNet-B0. The results are summarized in Table III, where a comparison is made between random data splitting and K-fold cross-validation, highlighting the differences in model performance and consistency.

**TABLE III.** Random Split vs. Stratified 5-Fold Cross-Validation.

| **Dataset** | **Model** | **Random 80:20** | **Stratified K-Fold (K=5)** |
|---|---|---|---|
| Original (700) | ResNet-50 | 40.71% | 52.00% ± 5.86 |
|  | EfficientNet-B0 | 46.43% | 53.86% ± 4.46 |
| 1× aug. (1400) | ResNet-50 | 69.29% | 85.07% ± 2.49 |
|  | EfficientNet-B0 | 73.21% | 86.21% ± 1.67 |
| 15× aug. (11200) | ResNet-50 | 92.90% | 93.76% ± 0.50 |
|  | EfficientNet-B0 | 92.59% | 95.89% ± 0.36 |

Table III shows that K-fold cross-validation produces clearly higher and more stable accuracy than a single random split. On the original dataset, both ResNet-50 and EfficientNet-B0 achieved low accuracy with random splitting (40.71% and 46.43% respectively), reflecting the limitations of training on a small dataset. When evaluated with K-fold cross-validation, their performance improved modestly to around 52% with relatively high variability across folds, indicating instability due to limited data. With 1× augmentation, the models showed clear improvements: random splits yielded 69.29% (ResNet-50) and 73.21% (EfficientNet-B0), whereas K-fold cross-validation revealed much stronger generalization with accuracies of 85.07% ± 2.49 and 86.21% ± 1.67 and reduced variance, confirming the benefit of augmentation. Finally, with 15x augmentation both models achieved high and consistent results: ResNet-50 reached 92.90% with random splitting and 93.76% ± 0.50 with K-fold cross-validation, while EfficientNet-B0 outperformed all configurations, reaching 92.59% with random splitting and 95.89% ± 0.36 under K-fold cross-validation. These results highlight that, although random splitting can provide a basic performance estimate, K-fold cross-validation delivers a more reliable and unbiased evaluation, particularly when combined with extensive data augmentation.

EfficientNet-B0 consistently outperformed ResNet-50 across all settings, demonstrating superior generalization and robustness, especially on larger augmented datasets. This advantage is consistent with the design of the two networks: EfficientNet-B0 uses compound scaling to balance depth, width, and resolution and reaches comparable or higher accuracy with far fewer parameters, which reduces overfitting on a limited medical-imaging dataset, while ResNet-50’s residual connections support stable optimization of a deep network. A similar pattern of EfficientNet and ResNet variants ranking among the strongest backbones for dental and other medical radiograph classification has been reported in the literature [36,37], indicating that the behavior observed here is not specific to our dataset.

### D. Statistical Analysis

The accuracy improved significantly as augmentation increased. Test accuracy rose from ≈40% (0×) to ≈64% (1×) to over 90% (15×) for the pre-trained models. The standard deviation was highest for 1× and 15x augmentation. The pre-trained architectures (ResNet, EfficientNet, MobileNet, VGG-16) showed stable, high performance under heavy augmentation, with EfficientNet-B0 and ResNet-50 achieving the most balanced results (Fig. 6).

**Fig 6.**
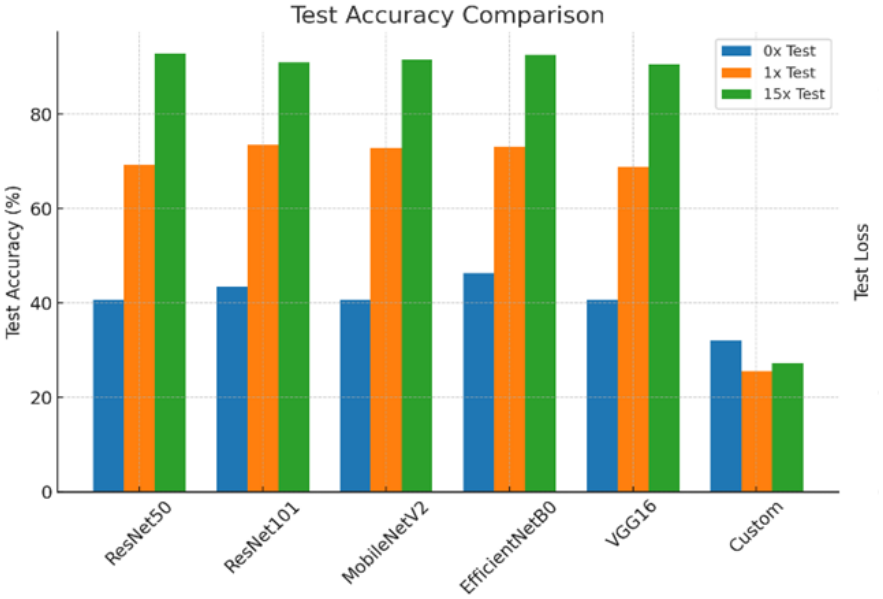
Model comparison across data-augmentation levels (0x, 1x, 15x) for the six architectures: test accuracy.

The statistical analysis confirmed that data augmentation had a highly significant effect on model performance in terms of both accuracy and loss. For test accuracy, a one-way ANOVA showed a significant difference across the three augmentation levels (F = 726.29, p < 3.03 × 10^−13^). Paired t-tests further confirmed that accuracy improvements were significant moving from 0× to 1× (p < 5.64 × 10^−6^), from 1× to 15x (p < 5.08 × 10^−5^), and from 0× to 15× (p < 1.57 × 10^−6^). For test loss, the ANOVA also indicated significant differences (F = 227.73, p < 2.86 × 10^−10^), with t-tests showing highly significant reductions from 0× to 1× (p < 0.0004), 1x to 15x (p < 3.44 × 10^−6^), and 0x to 15x (p < 3.85 × 10^−5^). As augmentation increased, mean test accuracy improved from ≈41% (x) to ≈64% (1x) and ≈91% (15x), while mean test loss decreased from ≈2.0 (0x) to ≈1.2 (1x) and ≈0.25 (15x). Thus, data augmentation not only enhanced classification performance but also stabilized learning by reducing loss and mitigating overfitting, leading to more robust and reliable models.

Applying stratified K-fold cross-validation significantly improved model performance across all data configurations compared with a traditional 80:20 random split (Fig. 7). The improvement was most pronounced on less-augmented datasets. On the original dataset, ResNet-50 exhibited a 27.73% improvement and EfficientNet-B0 a 16.00% improvement in accuracy when using stratified K-fold, highlighting the method’s effectiveness in ensuring balanced class representation across training and validation folds — particularly critical with limited data. With 1× augmentation, both models continued to benefit from stratified K-fold: ResNet-50 improved by 22.77% and EfficientNet-B0 by 17.76%, confirming that stratification can significantly enhance the reliability of model evaluation even when augmentation is used. With 15× augmentation, improvements became marginal: ResNet-50 and EfficientNet-B0 gained only 0.93% and 3.56% respectively, suggesting that extensive augmentation already stabilizes the training distribution and reduces dependence on advanced evaluation strategies. Overall, stratified K-fold cross-validation is a valuable technique, particularly in scenarios with limited or moderately augmented data, where it ensures fairer and more consistent model evaluation by mitigating data imbalance across splits.

**Fig 7.**
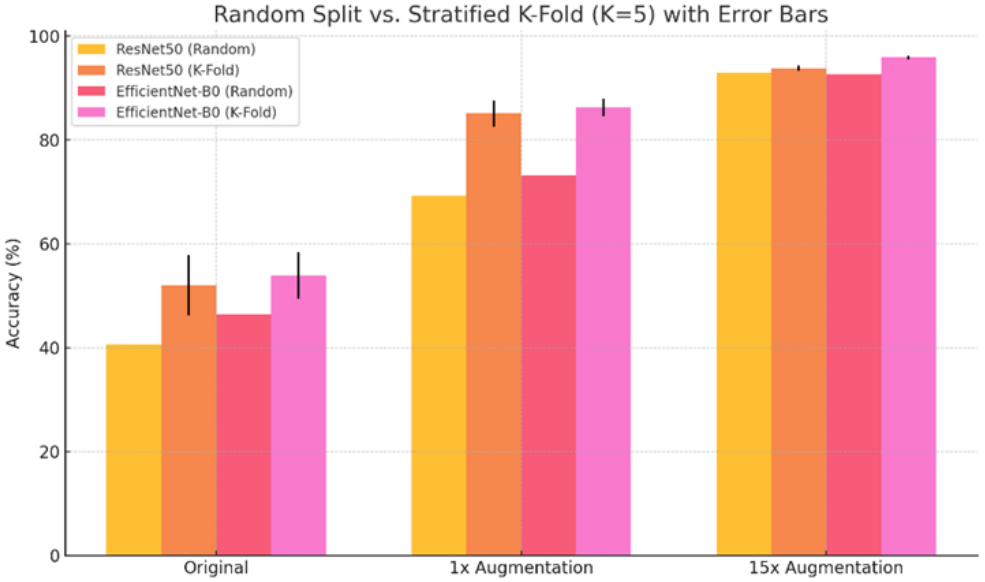
Random split vs. stratified 5-fold cross-validation for the three dataset sizes: mean accuracy and standard deviation for ResNet-50 and EfficientNet-B0.

The accuracy obtained here is consistent with, and in several cases exceeds, results reported for CNN-based dental-radiograph classification. For example, prior OPG and intraoral classification studies using transfer learning have reported accuracies in the 85–99% range [36,37]; the 95.89% achieved by EfficientNet-B0 under stratified cross-validation in this work falls at the upper end of that range, while addressing the distinct task of positioning-artefact classification.

### E. Limitations and Future Work

The ability to investigate and integrate additional datasets was severely constrained by time, which limited broader validation and may have introduced some selection bias. This restriction may affect how broadly the results can be applied because data gathered from a small sample might not fully reflect all clinical scenarios. In addition, several OPG images contained multiple artefacts; because the single-error classification criterion adopted in this study required only one artefact per image, those images were excluded. Although this criterion simplified classification, it also reduced the number of usable images and contributed to underrepresentation of rare artefacts. Consequently, the model may be less successful in recognizing and categorizing such uncommon mistakes. Overall, the robustness, accuracy, and clinical applicability of the classification approach may have been affected by these limitations such as limited dataset size, exclusion of complex cases, and limited diversity. This underscores the need for further research with larger and more varied datasets.

Future work will focus on three concrete directions. First, the dataset will be expanded and balanced so that all artefact types, including images with multiple co-occurring artefacts, are adequately represented. Second, complementary feature-extraction methods such as Local Binary Pattern (LBP) and Grey-Level Co-occurrence Matrix (GLCM) features combined with deep models will be evaluated for subtle, low-contrast artefacts. Third, the pipeline will be integrated into a real-time quality-control tool that returns immediate, explainable feedback to technicians and exports standardized quality-control reports, with explainable-AI methods used to improve transparency and clinical trust.

## V. Conclusion

This study compared the performance of five popular pre-trained transfer-learning models: ResNet-50, ResNet-101, MobileNetV2, EfficientNet-B0, and VGG-16. Three approaches using the original dataset without augmentation, moderate augmentation (1x, doubling the dataset), and strong augmentation (15x) were investigated to examine the effect of data augmentation. Stratified K-fold cross-validation and random splitting were the two evaluation frameworks used to assess each model.

Across all architectures, our results consistently showed that data augmentation greatly enhanced model performance. Increasing the level of augmentation improved accuracy and reduced validation loss, demonstrating how well it fosters robustness and generalization. EfficientNet-B0 and ResNet-50 were the two most notable pre-trained models; EfficientNet-B0 showed the greatest promise because of its ability to balance high accuracy with computational efficiency.

EfficientNet-B0 and ResNet-50 demonstrated similar top accuracies when evaluated using random splits, particularly under strong augmentation (15x). Stratified K-fold cross-validation produced even more robust results and a more accurate, less biased estimate of model performance. EfficientNet-B0 achieved the highest accuracy (95.89%) under this exacting test, followed by ResNet-50 (93.76%). In practical terms, a model of this accuracy can be embedded in the radiographic workflow as an automated quality-control step: it can flag positioning artefacts immediately after acquisition, prompt timely retakes before the patient leaves, reduce inter-observer variability in image grading, and generate objective, per-technician error summaries that support targeted training and routine performance reviews.

## Data Availability

The data underlying this study consist of real patient orthopantomogram (OPG) images collected and maintained at Ajman University, College of Dentistry. Due to patient privacy, confidentiality, and ethical considerations, the dataset cannot be made publicly available. The use of these images for this research was approved by the Research Ethics Committee of Ajman University. The ethical approval documentation is maintained at Ajman University under the following details: Project Title: "Detecting Inaccuracies in Panoramic Radiographic Images Using a CNN Image Classification Algorithm" Project Number: D-F-H-17-Mar Principal Investigator: Dalya Sharaf Approval Date: 24 April 2025. Access to the dataset may be considered upon reasonable request to Ajman University, subject to institutional approval, ethical requirements, and applicable data protection regulations.

## FUNDING

This research received no specific grant from any funding agency in the public, commercial, or not-for-profit sectors.

## Acknowledgment

The authors would like to thank Ms. Arya Lakshmi (X-ray Technician) at Ajman University for her assistance with data collection and image labelling.

## Appendix

The source code for reproducing this work is available at the [GitLab repository](https://gitlab.com/dalya.jts/djs380-project/-/tree/main). The README in the repository describes the code structure. Because the dataset consists of patient radiographs, it cannot be shared openly; it is available from the corresponding author on reasonable request, subject to institutional and ethical approval. The code that generates the confusion matrices, classification reports, and stratified K-fold splits for all dataset sizes is provided in the same GitLab repository.

## Notes

### Competing Interest Statement

The authors declare that they have no competing interests. All authors confirm that they have no financial or non-financial competing interests that could have influenced the work reported in this manuscript.

### Author Declarations

The study was reviewed and approved by the Research Ethics Committee of Ajman University, United Arab Emirates, on 24 April 2025 (Project No. D-F-H-17-Mar). The approved research proposal was entitled "Detecting Inaccuracies in Panoramic Radiographic Images Using a CNN Image Classification Algorithm," with Dalya Sharaf as the Principal Investigator. The study involved the use of patient orthopantomogram (OPG) images for research purposes. The ethical approval documentation is maintained at Ajman University.

